# Evaluating the causal role of statin LDL-C lowering in statin-induced new-onset diabetes: a Mendelian randomization study

**DOI:** 10.64898/2026.12.01.26369412

**Authors:** Soha A. Shahidi, Chris Dimitropoulos, Tanushree Haldar, Christopher Seaman, Thomas J. Hoffmann, Elizabeth Theusch, Marisa W. Medina, Akinyemi Oni-Orisan

## Abstract

**BACKGROUND:** Evidence suggests that statin-induced new-onset diabetes may occur through engagement of the drugs’ low-density lipoprotein cholesterol (LDL-C) lowering capabilities; however, this relationship has not been fully explored. The objective of this study was to clinically validate the effect of statin LDL-C lowering on statin-induced new-onset diabetes.

**METHODS:** We completed a secondary analysis using the All of Us Research Program, an electronic health record-linked biobank. We first constructed a statin-induced new-onset diabetes phenotype using covariate-adjusted Cox proportional hazards regression for statin users and propensity score-matched nonusers (1:2 ratio). To investigate the causal role of statin LDL-C lowering on statin-induced new-onset diabetes, we assessed the genetic overlap between statin LDL-C lowering and new-onset diabetes using two types of analytic instruments: a polygenic score and, to assess pleiotropy, a set of loci covering 4 potential statin efficacy mechanisms (*HMGCR*, *APOE*, *LPA*, and *SLCO1B1*). Both instruments were derived from studies of statin on-treatment LDL-C lowering efficacy. We then examined the instruments’ relationship with statin-induced new-onset diabetes.

**RESULTS:** A total of 5,493 statin users were eligible and matched to 10,986 nonusers. Statins increased the risk of new-onset diabetes with a hazard ratio (HR) of 1.42 (95% confidence interval [CI] 1.26-1.61, *P*=1.11×10^-8^). Inclusion of the polygenic score as a covariate did not change the association between statin and NOD (HR 1.42, 95% CI 1.26-1.61, *P*=1.14×10^-8^). Among individual candidate variants, there was an interaction between statin use and *HMGCR* variant rs17238484 on NOD risk (*P-interaction*=.04, HR_statin user_ 1.18, 95% CI 1.01-1.38, HR_nonuser_ 0.96, 95% CI 0.84-1.09, *P*=.52).

**CONCLUSION:** We, at most, identified a minimal causal role for statin LDL-C lowering in statin-induced new-onset diabetes. Our findings more likely suggest a predominantly statin pleiotropy origination for statin-induced new-onset diabetes. Further studies are necessary to identify additional mediators.

**Research Insights:** 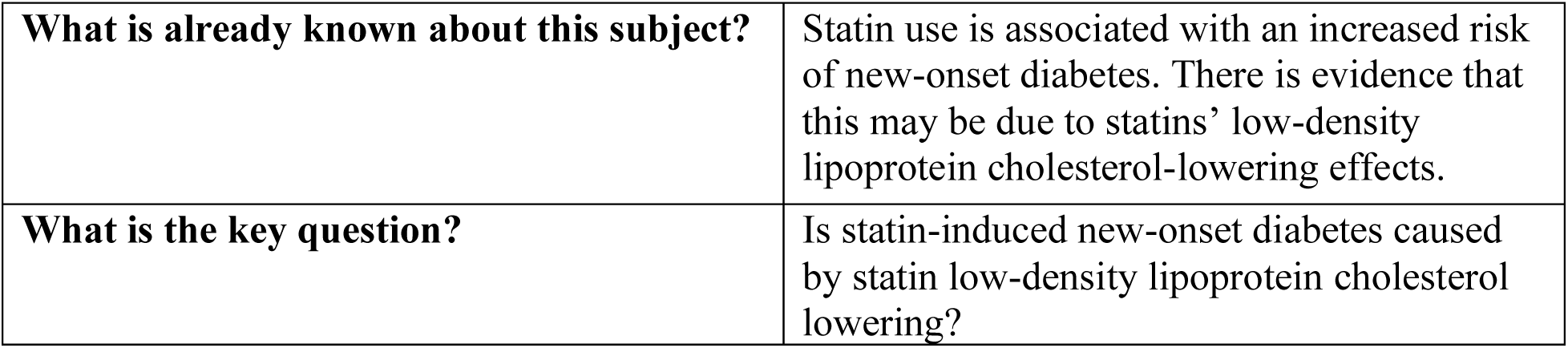

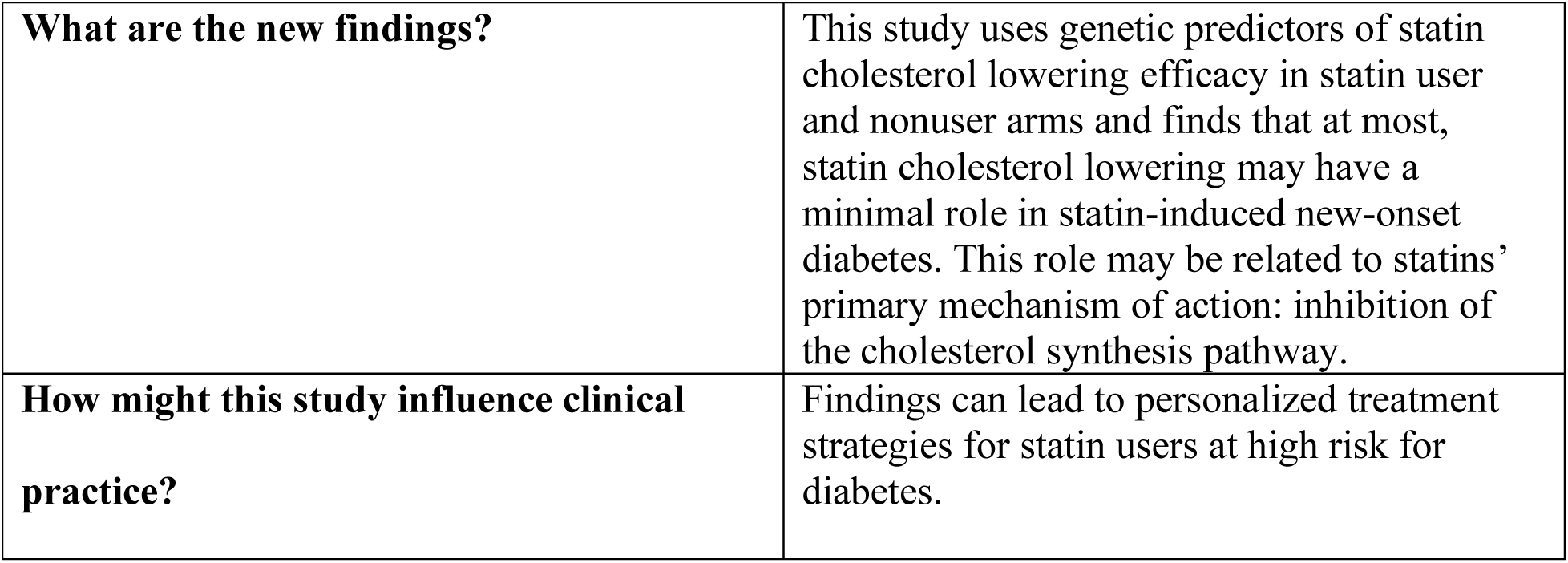

## Introduction

Statins reduce the risk of atherosclerotic cardiovascular disease (ASCVD), including myocardial infarction and stroke [1]. Despite these benefits, studies have also linked statin use to new-onset type 2 diabetes (NOD) [2]. Although the benefits of statin for ASCVD prevention outweigh the risks for statin-induced NOD on a population-wide scale [3], there may be individual patient subgroups for whom risk outweighs benefit [4]. The identification of these subgroups would pave the way for a precision medicine approach to treatment that maximizes benefit and avoids statin-induced NOD. A thorough understanding of statin-induced NOD progression would facilitate biomarker discovery for this adverse drug reaction, but the underlying mechanisms are not well understood. Evidence from a randomized controlled trial (RCT) meta-analysis sub-study suggests a potential on-target effect as the basis for statin-induced NOD [5, 6]; however, study design limitations make it difficult to validate this hypothesis. Other cholesterol-lowering medications, particularly PCSK9 inhibitors and bempedoic acid, have not shown the same increased risk of NOD as statins [7, 8]. The primary objective of this study was to clinically validate the causal role of statin low-density lipoprotein cholesterol (LDL-C) lowering in statin-induced NOD in a real-world cohort using study design features that address prior methodological limitations.

## Methods

### Data Source

We used data from participants in the All of Us Research Program (AoURP), an open-access data resource of adults aged ≥18 years funded by the National Institutes of Health with the goal of enrolling a representative sample of at least one million Americans [9]. The current study uses data from the All of Us Controlled Tier Dataset v8 (curated version 2024Q3R4), which contains >633,000 participants, including >447,000 participants with genomic data and >393,000 with electronic health record (EHR) data [10]. This version of the dataset was released to investigators on February 3, 2025, and contains EHR data through October 1, 2023. The data was analyzed with the AoURP Researcher Workbench cloud-based platform using the SQL-based AoURP Dataset Builder and Cohort Builder. We specifically used the following AoURP resources. EHRs that we used included pharmacy records, International Classification of Diseases (ICD) 9 and 10 diagnostic codes, and laboratory measurements. Specific records used are included in the Supplemental Methods. Hemoglobin A1c (HbA1c) is reported in the units of percentage within the AoURP; conversions to mmol/mol were done once extracted using the following formula: A1c (mmol/mol) = 10.929*(A1c (%) – 2.15) [11].

Genomic data came from the AoURP’s short read whole genome sequencing data (srWGS) using the AoURP’s Allele Count/Allele Frequency (ACAF) threshold callset. The ACAF threshold callset includes variants of at least 1% minor allele frequency or 100 minor allele count in any of its computed ancestry subpopulations [12]. This callset contains more than 99 million variants. Available genomic data from AoURP also included genome-wide principal components (PCs) to measure continental genetic similarity. A total of 16 PCs were available. These were calculated by AoURP using Hail 0.2’s hwe_normalized_pca method [13].

Other types of data (e.g. survey data, death data, and physical measurements) used included body mass index (BMI), self-identified race, self-identified sex-at-birth, year of birth, date of death, and tobacco smoking status.

This study was approved by the University of California, San Francisco Institutional Review Board (22-37755).

### Study Population and Phenotype

#### Study Population

The study population consisted of eligible statin users and their matching statin nonusers with srWGS data available. Participants were classified as eligible statin users if they had (1) at least one statin dispensing record, (2) adequate (≥30 days) follow-up time after statin initiation for the development of NOD, (3) adequate (≥180 days) time before the first statin dispensing record to increase the likelihood that statin use was truly an initiation, (4) ≥10% decrease in LDL-C as a biomarker of statin adherence (change in LDL-C further described below), and (5) no diabetes (based on ICD codes, pharmacy records, or laboratory measurements; specific records in supplement) prior to the “index” time point (index is described further below). Details for statin nonusers are also further described below.

#### Outcome and Variable Definitions

NOD was defined according to the “Type 2 Diabetes Mellitus Electronic Medical Record Case and Control Selection Algorithms” developed at Northwestern University [12]. Briefly, this algorithm uses ICD-9 codes, diabetes drug dispensing records, and laboratory test results to identify NOD cases. We modified this algorithm by including the use of ICD-10 codes.

The presence for each of the following diabetes risk factors was assigned to individual participants if they occurred at or before the designated index date: low HDL-C (≤40 mg/dL for males, ≤50 mg/dL for females), high TG (≥150 mg/dL), high BMI (≥25), prior smoking, ≥2 hypertension ICD codes, prior prediabetes (fasting glucose from 100-125mg/dL, random glucose from 140-199mg/dL, or HbA1c from 5.7-6.4%), prior gestational diabetes. If records on any of these critical factors were missing, the participants were excluded.

Baseline and percent change following statin treatment in LDL-C, glucose, and HbA1c were also obtained for eligible participants. All available records of these measures were extracted for each eligible participant, and outliers below 0 mg/dL or mmol/mol and above 1000 mg/dL or mmol/mol were excluded. Baseline was defined as the most recent measure before the index date. The percent change in LDL-C was calculated between baseline LDL-C (X) and the first LDL-C measure taken at least 3 weeks after index (Y) using the formula (Y – X)/X * 100%, as previously conducted [14]. The three-week threshold was chosen similar to prior work [15] due to evidence that LDL-C reaches steady state after only a few weeks of statin therapy [16]. The percent change in glucose and HbA1c was calculated between baseline of that measure (X) and the last measure taken before the end of follow-up (Y) using the formula (Y – X)/X * 100% [14].

#### Generation of a Longitudinal Statin Response Phenotype

For our phenotype, we generated a right-censored, time-to-first-event drug response phenotype for NOD. Follow-up time for each participant started at index; the index date was defined as the start date of their first statin prescription. We followed an intention-to-treat model from the time of index. Thus, statin users were assigned a statin type, intensity, and lipophilicity based on that prescribed at index.

Participants were also assigned an American Heart Association (AHA)/American College of Cardiology (ACC) statin LDL-C lowering intensity group (high, moderate, and low) based on the index type and dose [1]. The end of follow-up date for each participant was defined as either their event (i.e., NOD) or censorship date. Censorship date was based on the latest glucose or HbA1c measurement date in the EHR unless a date of death was available.

To reduce confounding by treatment indication and baseline disease risk, we conducted matching [17]. Statin users were matched to two statin nonusers each. To do this, we used a hybrid approach where variables were matched by exact match (self-identified sex-at-birth), prespecified threshold of continuous variables (index age within 6 months; follow-up duration within 6 months), or propensity score (for the NOD outcome and risk factors listed in Outcome and Variable Definitions). To create a pool of potential statin nonusers for matching, each were assigned potential index dates based on when they received glucose or HbA1c laboratory measurements. Eligible statin nonusers include participants with (1) at least one glucose or HbA1c laboratory measurement, (2) adequate (≥30 days) follow-up time after index for the development of NOD, (3) inadequate (<30 days, considered too recent to impact outcomes [17]) follow-up after statin initiation if applicable, and (4) no diabetes before index. Diabetes risk factors, baseline LDL-C, and percent change in LDL-C were assigned at each potential index date. For an eligible statin nonuser to be matched to an eligible statin user at ≥1 potential index date, they were required to have a propensity-score within 0.01 of the eligible statin user, which was identified after testing multiple thresholds for balance between participant loss and similarity. Eligible statin nonusers were matched to each user in the sequential order by age youngest to oldest at index of the users as previously done [17]. Once a potential statin nonuser index date was matched, all their other index dates were removed from the pool of potential matches. If multiple statin nonuser index dates were eligible, the youngest by age was chosen. Each statin user for which two nonusers could not be matched was not included in the study population.

The final study population consisted of eligible statin users and their corresponding nonusers. To differentiate true statin-induced NOD from NOD due to other causes in statin users, we generated a statin-induced NOD phenotype, running a Cox regression model with statin treatment group (user versus nonuser) as the predictor. We considered the interaction of NOD between statin users and nonusers to be indicative of statin-induced NOD. Self-identified sex at birth, index age, low HDL-C, high TG, high BMI, smoking status, prediabetes status, and gestational diabetes were included as prespecified covariates. Multiple Cox regression models with statin regimen characteristics at index (statin type, statin intensity, or statin lipophilicity versus nonuser) as predictors were also run with the same prespecified covariates.

Cox proportional hazards models were repeated in prespecified strata based on adherence status, sex at birth, and age group. The prespecified age ranges (i.e., under 40 years old at index, between 40 and 75, and over 75) were based on commonly used treatment groups in the 2019 AHA primary prevention guidelines [18].

#### Justification for the Use of Population Descriptors

After careful consideration including consultation with relevant resources [19, 20], we decide to limit our study population to participants who self-identified as White or Middle Eastern or North African (MENA). This was done to (1) minimize bias from environmental effects that may be correlated with race and (2) ensure that the statin LDL-C response polygenic score (PGS) applied in this study was valid for the study population. This PGS was generated from a prior genome-wide association study (GWAS) [14] of participants assigned to a European superpopulation (EUR) genetic similarity array based on self-identified race/ethnicity/nationality; applying them to genetically distinct groups would have introduced differential measurement error across participants [21]. We considered multiple alternative strategies including a multi-ancestry meta-analysis (using ancestry-concordant polygenic scores). However, even ancestry-concordant statin LDL-C polygenic scores from minoritized groups are less accurate than EUR-derived scores applied to participants with EUR-like genetic similarity. Moreover, the relatively limited sample sizes in minoritized groups further preclude robust and interpretable estimates for these participants. We also considered pooling all participants into a single group for analyses. We decided against this because current expert guidance recommends against cross-ancestry pooling for PGS [19]. Even if statistical power is increased, doing so can mask true associations (or the lack of an association) for minoritized groups and thereby exacerbate health disparities, especially when the PGS is known to perform unequally across populations. Future studies should prioritize understudied study populations.

### Genetic Instruments

To investigate whether statin LDL-C lowering efficacy causally contributes to statin-induced NOD, we used two types of genetic instruments. To start, we used a PGS as a proxy for overall statin LDL-C lowering [14]. To assess pleiotropy, we selected candidate variants in three loci (*APOE*, *SLCO1B1*, and *LPA*) with well-known effects on statin LDL-C lowering efficacy, all included in the PGS and associated with different statin LDL-C lowering mechanisms. Lastly, we selected variants in the *HMGCR* locus as a proxy for statins’ mechanism of action, inhibition of HMG-CoA reductase [6].

For these genetic instruments to be valid, they must meet the three MR assumptions: (1) relevance; the instruments are associated with the exposure (2) exchangeability; there are no causes of the instruments that also influence the outcome, and (3) the exclusion restriction; the instruments do not affect the outcome other than through the exposure [22].

To address the relevance assumption, we chose instruments with strong associations to our exposure, statin LDL-C lowering, found in previous studies [6, 14, 23]. We also evaluated the association of our instruments with change in LDL-C (as defined above) in our cohort of statin users, finding F-statistics and correlation to assess weak instrument bias. The exchangeability assumption is supported by the random allocation of alleles at conception. The exclusion restriction assumption is supported by our decision to use both a PGS and candidate variants to account for potential pleiotropy.

#### Polygenic Score

We constructed a PGS using summary statistics from a previous GWAS of statin LDL-C lowering efficacy in a broad European population [14]. Variants were chosen using the pruning and thresholding method [24] including an *R^2^* threshold of 0.2 for linkage disequilibrium and a *P* value threshold of 5 x 10^-6^. Linkage disequilibrium pruning was done using the 1000 Genomes reference EUR superpopulation [25]. Only variants with a minor allele frequency >1% in our study population were selected. We used PLINK v2.0 [26] to generate the PGS with individual scores calculated as the sum of alleles (weighted by corresponding GWAS effect sizes). Scores were log-normalized prior to downstream analyses (with a lower score indicating an anticipated more intense LDL-C lowering from statin therapy [14]).

#### Candidate Variants

To reduce the likelihood of bias from pleiotropy [27], we also chose six candidate variants with known associations to statin LDL-C lowering efficacy. Each locus represents a different mechanism affecting statin LDL-C lowering. First, we included variants in *HMGCR* (rs17238484, rs12916) [5], to serve as a proxy for statin HMG-CoA inhibition and as a positive control for statin-induced NOD risk [6]. The other loci chosen are as follows: *APOE* (rs429358, rs7412) [14, 23], affecting cholesterol uptake from the bloodstream into the liver [28]; *SLCO1B1* (rs4149056) [14, 23], affecting the amount of circulating statin in the liver [29]; and *LPA* (rs10455872) [14, 23], affecting the proportion of circulating LDL-C able to be cleared by statins [30].

### Statistical Analysis

Our primary analysis compared hazard ratios for statin-induced NOD estimated from models with and without adding our LDL-C lowering PGS as a covariate. Differences between hazard ratios were evaluated using a heterogeneity test (Cochran’s Q). Self-identified sex at birth, index age, low HDL-C, high TG, high BMI, smoking status, prediabetes status, and gestational diabetes were included as prespecified covariates to both models. The 16 continental genome-wide PCs were included as covariates in the PGS model to account for population structure. Our secondary analysis was a repeat of the primary analysis, except statin NOD effect comparisons were conducted between independent groups based on PGS tertiles (i.e., high, moderate, and low statin LDL-C efficacy). Potential pleiotropy may occur when PGS are used as genetic instruments [31]. To address this, we conducted sensitivity analyses using individual candidate variants as separate instrumental variables in place of the LDL-C lowering PGS. Power for each candidate genetic instrument at an 80% threshold was calculated with a type I error probability of 5%.

All analyses were done using R software (version 4.5.0) [32]. Cox proportional hazards models were run using the survival package (version 3.8-3) [33]. Unless otherwise noted, we considered *P*<.05 to be statistically significant.

## Results

### Clinical Characteristics

A total of 5,493 statin users and 10,986 matched nonusers made up the study population (Figure 1). As expected, based on matching, study population characteristics were similar between users and nonusers at the time of index (Table 1). Among users, the most commonly dispensed statin at index was atorvastatin (56.5%) followed by simvastatin (19.6%) (see Supplemental Figure 2 for all statin types). The proportion of participants with prediabetes at index was 21.4%. The median (IQR) age at index was 61.1 (15.2). A total of 59.1% were female. 0.7% of the population self-identified as MENA.

**Figure 1.**
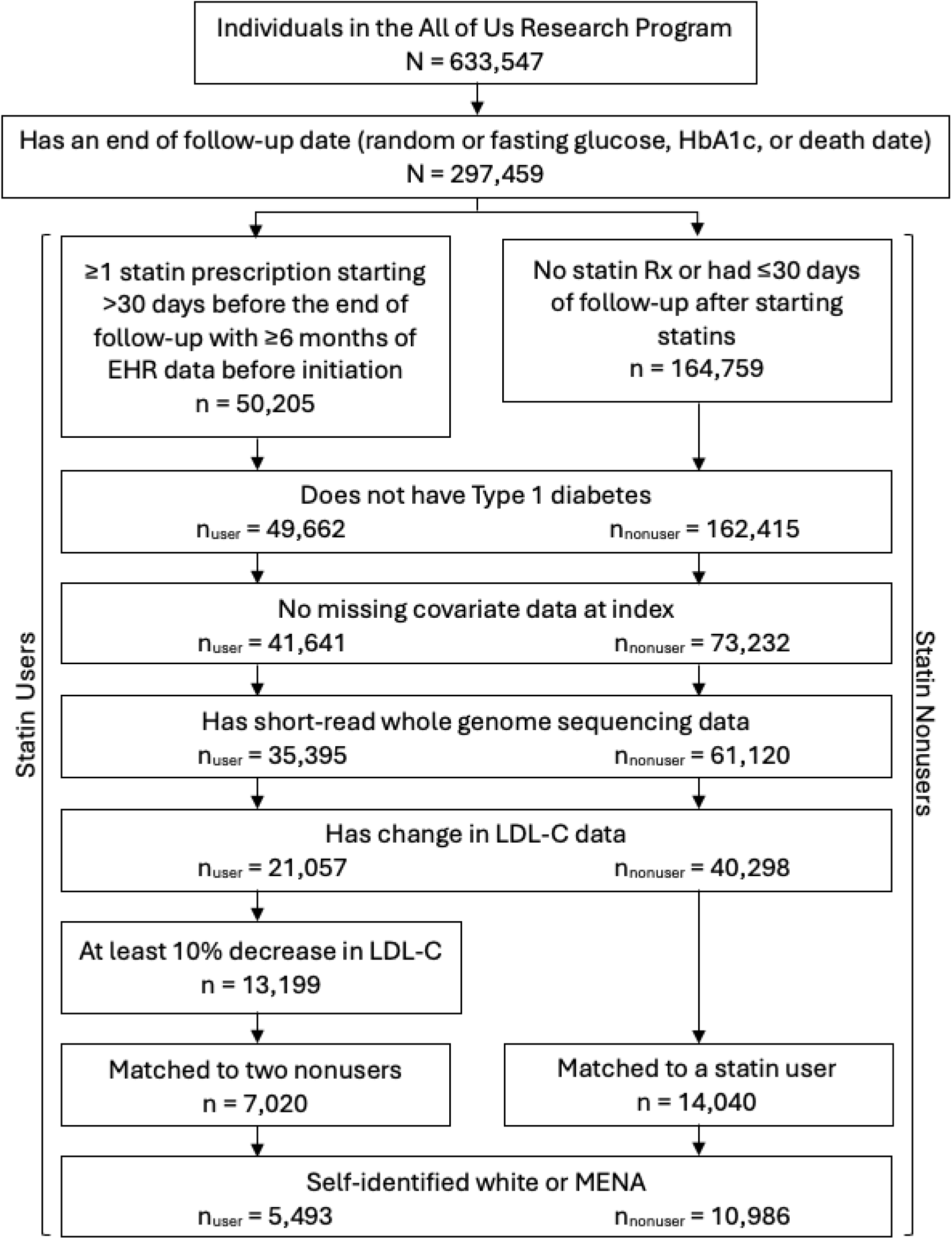
Cohort selection flowchart.

**Table 1.** Clinical characteristics of the study population.

| Characteristic | Nonuser (N = 10986) | User (N = 5493) |
|  | N (%)<sup>a</sup> | N (%)<sup>a</sup> |
|---|---|---|
| NOD events | 656 (6.0) | 467 (8.5) |
| Male | 4488 (40.9) | 2244 (40.9) |
| Middle Eastern or North African | 82 (0.7) | 32 (0.6) |
| Index<sup>b</sup> age, median (IQR), years | 61.2 (15.2) | 60.9 (14.9) |
| Follow-up time, median (IQR), years | 4.9 (6.6) | 5.0 (6.6) |
| Low HDL-C<sup>c</sup> | 4035 (36.7) | 2478 (45.1) |
| High TG<sup>d</sup> | 3509 (31.9) | 1841 (33.5) |
| High BMI<sup>e</sup> | 6777 (61.7) | 3453 (62.9) |
| Prediabetes<sup>f</sup> | 2582 (23.5) | 942 (17.1) |
| Ever smoked<sup>g</sup> | 3316 (30.2) | 1554 (28.3) |
| Hypertension<sup>h</sup> | 4080 (37.1) | 2404 (43.8) |
| Gestational diabetes<sup>i</sup> | 33 (0.3) | <20 |
| Propensity score<sup>j</sup>, mean (SD), % | 6.2 (6.3) | 6.1 (6.3) |
| % Adherence<sup>k</sup>, mean (SD) | NA | 59.7 (33.2) |
| Adherent<sup>l</sup> | NA | 1706 (31.1) |
| LDL-C at index<sup>m</sup>, median (IQR), mg/dL | 109.0 (40.0) | 142.0 (50) |
| % Change in LDL-C<sup>n</sup>, median (IQR) | +0.8 (25.2) | -38.7 (23.0) |
| Glucose at index<sup>o</sup>, median (IQR), mg/dL | 97.0 (20.0) | 96.0 (15.0) |
| % Change in glucose<sup>p</sup>, median (IQR) | +0.9 (21.2) | +2.4 (20.4) |
| HbA1c at index<sup>q</sup>, median (IQR), mmol/mol | 39.9 (3.3) | 37.7 (5.5) |
| % Change in mmol/mol HbA1c<sup>r</sup>, median (IQR) | -1.2 (11.1) | +2.9 (13.2) |

<sup>a</sup>Unless otherwise indicated.
<sup>b</sup>Index defined as date of statin initiation for statin user and the date of matched glucose or hemoglobin A1c (HbA1c) measure for statin nonusers. All clinical characteristics (except adherence, and percent change measures) come from the most recent record before index.
<sup>c</sup>Low HDL-C defined as ≤40 mg/dL for males, ≤50 mg/dL for females.
<sup>d</sup>High TG defined as ≥150 mg/dL.
<sup>e</sup>High BMI defined as ≥25 kg/m<sup>2</sup>.
<sup>f</sup>Defined as having a fasting glucose between 100-125 mg/dL, a random glucose between 140-199 mg/dL, and a HbA1c of 5.7-6.4%.
<sup>g</sup>Defined as having at least one smoking observation record.
<sup>h</sup>Defined as having at least two hypertension ICD9 or 10 codes.
<sup>i</sup>Defined as having at least one gestational diabetes ICD9 or 10 code. Participant counts less than 20 censored due to the All of Us Research Program’s Data and Statistics Dissemination Policy [34].
<sup>j</sup>Predicted probability of statin use using a logistic regression model adjusted for sex at birth, self-identified ancestry, index age, low HDL-C status, high TG status, high BMI status, prediabetes status, smoking status, hypertension status, and gestational diabetes status. A higher score indicates a higher probability of statin use.
<sup>k</sup>Adherence defined as the proportion of days covered by statin prescriptions multiplied by 100% to get the percentage of days covered.
<sup>l</sup>Number of statin users with at least 80% adherence.
<sup>m</sup>Most recent LDL-C measure taken before index.
<sup>n</sup>Percent change in LDL-C between the baseline and first LDL-C measure taken at least 3 weeks after index.
<sup>o</sup>Most recent glucose measure taken before index among the subset of matched sets in which measurements were available (3,950 statin users and 7,900 nonusers).
<sup>p</sup>Percent change in random glucose between the baseline and last random glucose measure before end of follow-up.
<sup>q</sup>Latest HbA1c measure before index among the subset of matched sets in which measurements were available (78 statin users and 156 matched nonusers).
<sup>r</sup>Percent change in HbA1c between the index and last HbA1c measure before end of follow-up (among subset of matched sets with measures).

Flow diagram of study selection. Continuous lab measures (high-density lipoprotein cholesterol, triglyceride, and body mass index) unavailable at index were deemed missing covariates.

EHR, electronic health records; HbA1c, hemoglobin A1c; LDL-C, low-density lipoprotein cholesterol; MENA, Middle Eastern or North African; Rx, prescription

BMI, body mass index; HbA1c, hemoglobin A1c; HDL-C, high-density lipoprotein cholesterol; ICD, International Classification of Diseases; LDL-C, low-density lipoprotein cholesterol; NOD, new-onset diabetes; SD, standard deviation; TG, triglycerides.

### Statin-induced NOD phenotype

A total of 467 (8.5%) statin users and 656 (6.0%) nonusers developed NOD. The median (IQR) follow-up time was 4.95 (6.60) years for users and 4.94 (6.62) years for nonusers. Statin use was associated with an increase (HR 1.42, 95% CI 1.26-1.61; *P*=1.11×10^-8^; Figure 2) in the risk of developing NOD. See the Supplement Figure 1 statin effects on NOD (statin-induced NOD) subdivided by clinical and demographic factors at index. The median (IQR) percent change in LDL-C from index was -38.7% (23.0%) in statin users and +0.80% (25.2%) in nonusers. When adjusted for traditional diabetes risk factors at baseline, the mean percent change in LDL-C from index in statin users compared to nonusers was -40.7% (95% CI -41.5--39.9%, *p*<2×10^-16^).

**Figure 2.**
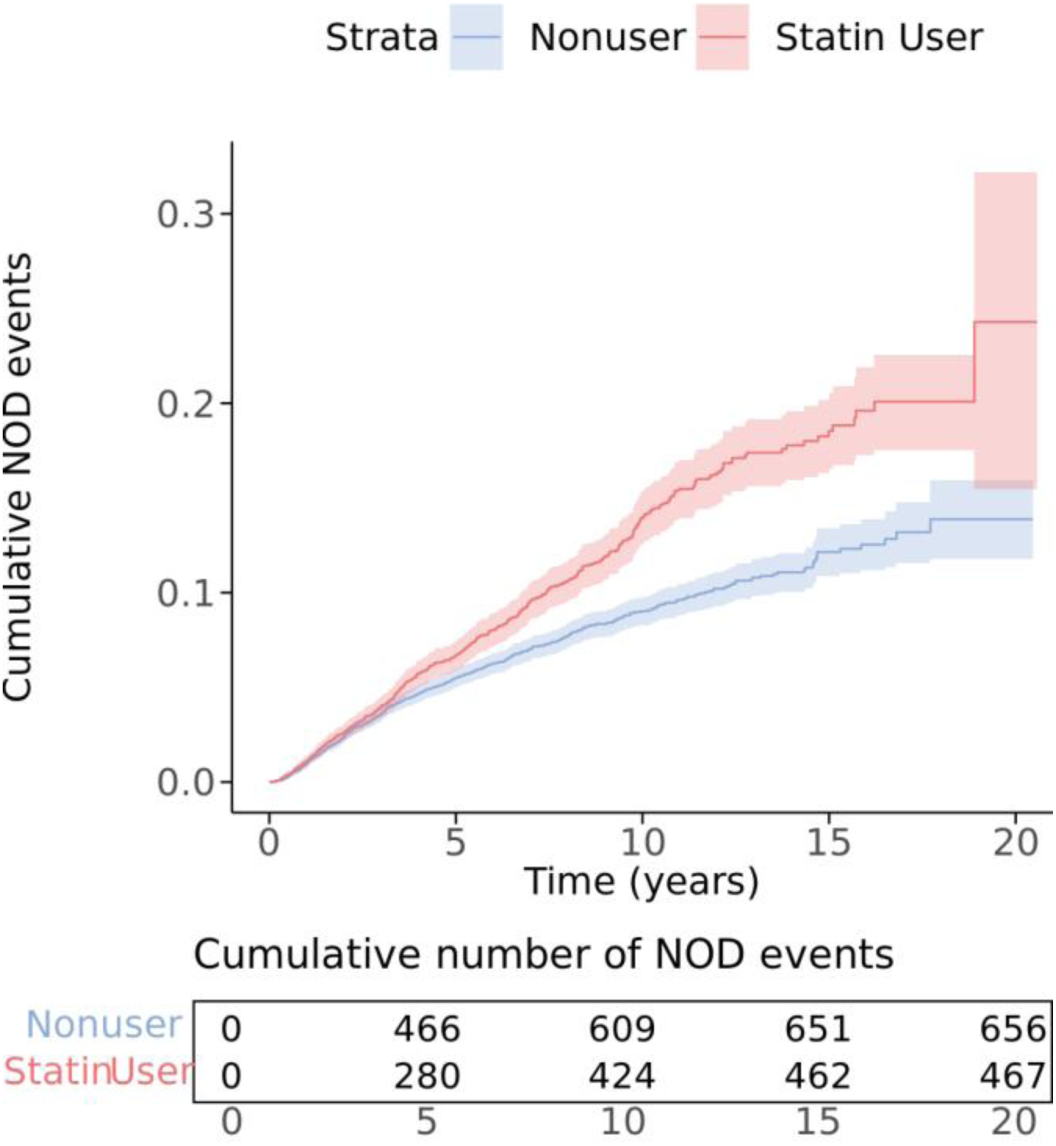
Cumulative events curve of new-onset diabetes (NOD) events over time stratified into statin use and nonuse.

Cumulative events curve depicting observed number NOD events over time stratified into statin users (n=5,493) and nonusers (n=10,986). Statin users were propensity score-matched to nonusers on a 1:2 basis. Adjusted for diabetes risk at index, statin users saw an increased risk of NOD (HR 1.42, 95% CI 1.26-1.61; *P*=1.11×10^-8^).

CI, confidence interval; HR, hazard ratio; NOD, new-onset diabetes

For statin users with statin intensity designations (n=4,676), the median (IQR) percent change in LDL-C was -29.7% (19.6%) in low intensity statin users, -38.5% (21.8%) in moderate intensity statin users, and -46.3% (24.0%) in high intensity statin users.

For participants with random glucose measures (n_statin user_=3,950 n_nonuser_=7,900), there was a median (IQR) percent change in random glucose of +2.4% (20.4%) in statin users, and +0.9% (21.2%) in nonusers. When adjusted for traditional diabetes risk factors at index, the mean percent change in random glucose in statin users compared to nonusers was +3.2% (95% CI 2.2-4.2%, *P*=4.87×10^-10^). Meanwhile, for participants with HbA1c measures (n_statin user_=39, n_nonuser_=78), the median (IQR) percent change was +2.9% (13.2%) in statin users and –1.2% (11.1%) in nonusers. When adjusted for baseline diabetes risk, the mean percent change in HbA1c in statin users compared to nonusers was +4.9% (95% CI 0.3-9.6%, *P*=.04).

### Statin LDL-C Lowering Efficacy PGS

The final PGS contained 68 independent variants across 30 unique genes (Supplemental Table 1) [14]. The loci represented by the most PGS variants (6 each) were *LPA* and *IGF2R*. The PGS-predicted statin percent change in LDL-C (mean [SD]) was similar in statin users (-20.9% [0.9%]) and nonusers (-21.0% [0.8%]), showing that both groups were genetically similar. Once split into tertiles by PGS, we observed a slight gradient in PGS-predicted statin LDL-C percent change (mean [SD] percent lowering from index) with -20.2% (1.1%) in the low statin LDL-C efficacy PGS group (n=5,491), -21.2% (0.1%) in the moderate efficacy PGS group (n=5,322), and -21.5% (0.1%) in the high PGS group (n=5,666).

Across AHA/ACC statin intensity groups, mean (SD) percent change in LDL-C of the high statin intensity group was -38.2% (15.2%), -38.0% (15.3%) in the moderate intensity group, and - 36.6% (14.9%) in the low intensity group.

### Association Between Statin-induced NOD and Statin LDL-C Lowering Efficacy PGS

The addition of the statin LDL-C lowering efficacy PGS as a covariate to the statin-induced NOD phenotype (HR 1.42 originally) did not modify the association between statin and NOD (HR 1.42, 95% CI 1.26-1.61, *P*=1.14×10^-8^).

Statin use was associated with NOD in the low (HR 1.48, 95% CI 1.20-1.83, *P*=2.29×10^-4^), moderate (HR 1.30, 95% CI 1.04-1.62, *P*=.02) and high (HR 1.48, 95% CI 1.20-1.82; *P*=1.87×10^-4^) predicted statin efficacy groups. Pairwise comparisons of the statin-induced NOD effect across the three statin efficacy PGS groups yielded no statistically significantly differences (Figure 3), and there was no significant trend between the groups (*P-trend*=.99).

**Figure 3.**
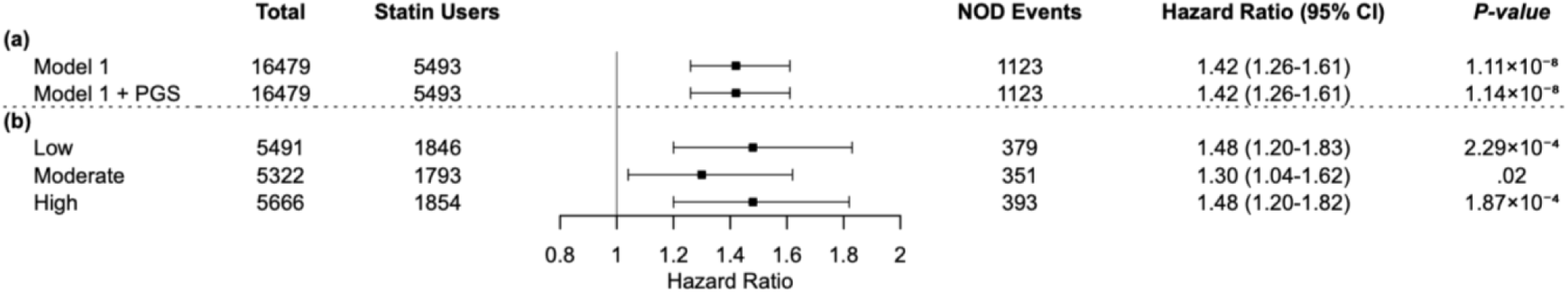
Statin-induced new-onset diabetes effects across different models or polygenic score (PGS) strata.

Forest plots depicting the effect of statin use on NOD by (a) presence or absence of PGS adjustment and (b) PGS tertile group. Model 1 includes self-identified sex at birth, index age, low HDL-C, high TG, high BMI, smoking status, prediabetes status, and gestational diabetes as covariates. Model 1 + PGS and PGS tertile stratified models also include 16 continental PCs. PGS indicates degree of genetic predisposition for statin low-density lipoprotein cholesterol (LDL-C) efficacy with high efficacy indicating more intense lowering. There were no differences between PGS strata (Low versus Moderate, *P*=.39; Moderate versus High, *P*=.39).

NOD, new-onset diabetes; PC, principal component

### Interaction Between Candidate Variants of Statin LDL-C Lowering Efficacy and Statin Use on NOD

Consistent with the lack of association between statin LDL-C efficacy PGS and statin-induced NOD, the candidate variants in loci included in the PGS (*APOE*, *SLCO1B1*, and *LPA*) did not show an interaction with statin use on the risk of statin-induced NOD (Figure 4). The strongest association was observed for rs17238484 in the *HMGCR* locus. This variant yielded an HR of 1.18 for NOD in statin users (95% CI 1.01-1.38, *P*=.03) and an HR of 1.04 (95% CI 0.95-1.15, *P-interaction*=.04 for statin users versus nonusers) for the interaction with statin use.

**Figure 4.**
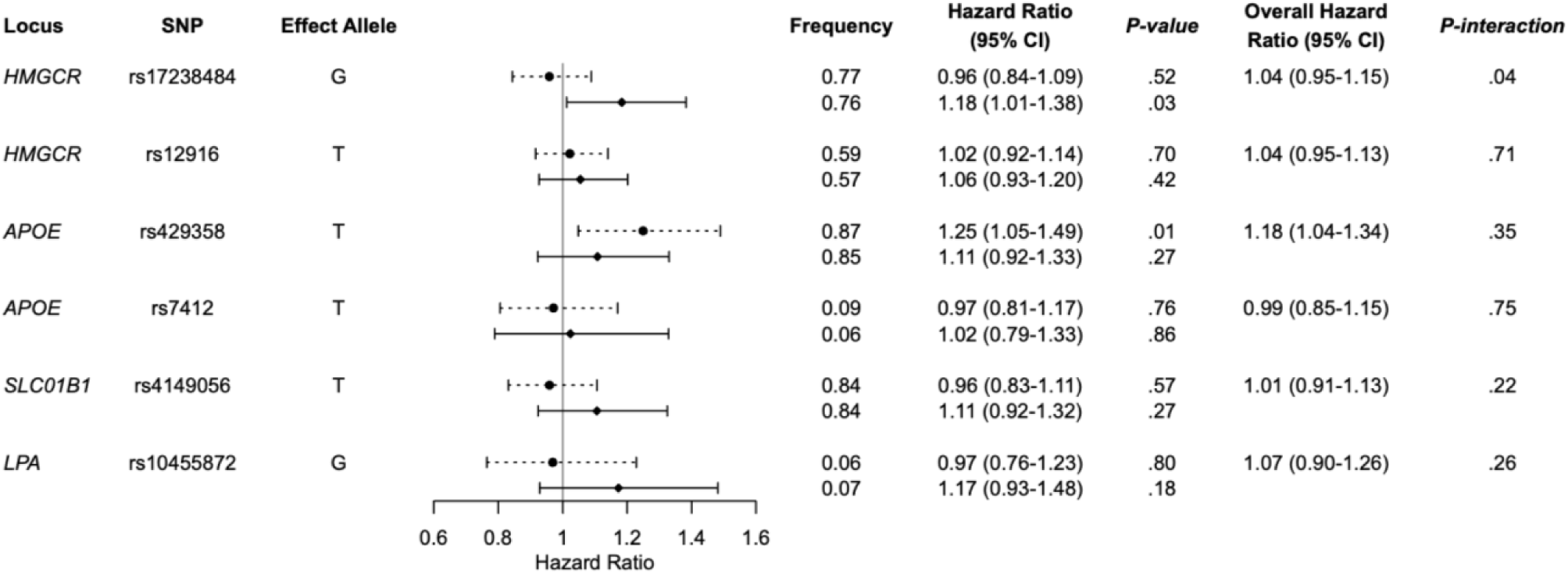
Effect of statin low-density lipoprotein (LDL-C) lowering candidate variants on new-onset diabetes (NOD) in statin users and nonusers.

Analyses for the interaction of six candidate variants known to be associated with statin LDL-C lowering on NOD by use (solid lines) versus nonuse (dotted lines). Frequencies are for the effect allele in each treatment group. *P-interaction* represents the probability that each risk allele affects statin users and nonusers differently.

## Discussion

This report adds to the growing body of evidence on the potential mechanisms underlying statin-induced NOD. Specifically, we found that statin-induced NOD was minimally explained by statin LDL-C lowering. To our knowledge, this is the first study that uses both a polygenic score and candidate variants for statin LDL-C lowering to determine the potential mechanisms underlying statin-induced NOD risk, and one of the first to look at genetic risk in conjunction with statin use (Table 2 elaborates on strengths for our study relative to prior investigations). Our study benefits from a large study population, a robust drug response phenotype, a long-term range of follow-up, and rigorous analytical instruments. The use of both statin user and nonuser arms allowed us to test for a true pharmacogenetic association for our genetic instruments.

**Table 2.** Comparison of current study design with existing literature on genomic basis of statin-induced new-onset diabetes.

|  | Study type | Validated NOD phenotype | Non-European participants | Time-to-event | Statin user arm | Polygenic score | Candidate variants |
|---|---|---|---|---|---|---|---|
| Zhang et al. [35] | MR |  |  |  |  |  | X |
| Santos-Ferreira at al. [36] | MR |  |  |  | X |  | X |
| Ference et al. [37] | MR |  | X |  |  |  | X |
| Klimentidis et al. [38] | GWAS |  | X |  |  |  |  |
| Andersson et al. [39] | MR |  | X |  |  | X |  |
| Lotta et al. [40] | MR |  |  |  |  |  | X |
| Park et al. [41] | GWAS |  |  |  | X |  |  |
| Smit et al. [42] | MR |  |  |  |  | X |  |
| Swerdlow et al. [5] | MR |  |  |  |  |  | X |
| Yang et al. [43] | MR |  | X |  |  |  | X |
| Liu et al. [44] | MR | X |  |  |  |  | X |
| Liu et al. [45] | MR |  |  |  | X |  | X |
| Current Study | MR | X |  | X | X | X | X |

GWAS, genome-wise association study; MR, mendelian randomization; NOD; new-onset diabetes

The use of statins was associated with a 42% increased risk of NOD compared to nonusers. This phenotype agrees with a large body of evidence that has established statin-induced NOD as a real adverse drug reaction over the past couple decades [3, 46–48]. Our statin-induced NOD effect size is larger than that derived from randomized controlled trial data, which tend to be in the 1.09 to 1.13 range [49] [50]. However, our observed effect falls closely in line with observational meta-analysis results (including a meta-analysis of 20 observational studies by Casula et al., which found a relative risk of 1.44 [95% CI 1.31-1.58] in statin users compared to nonusers) [2]. Additionally, we observed heterogeneity in statin-induced NOD risk by statin regimen characteristics (type, intensity, lipophilicity). This is consistent with heterogeneity across the aforementioned studies, which also vary by statin regimen. Finally, statin use was associated with LDL-C lowering, increasing glucose, and increasing HbA1c compared to nonuse. These results provide validation for the statin-induced NOD phenotype and ultimately strengthen confidence in our primary findings.

We used summary statistics from one of the largest GWAS for statin LDL-C; from this, we generated a PGS that served as a genetic instrument for therapeutic cholesterol lowering efficacy [14]. To avoid potential bias resulting from pleiotropy of the PGS, we also used strong statin LDL-C lowering candidate variants and variants with known associations with statin’s mechanism of action as a second set of instruments [6]. These variants represent four potential mechanisms affecting statin LDL-C lowering, allowing us to determine which may play a causal role in statin-induced NOD. Using both analytical instrument types together further supports the robustness of our primary findings.

Our primary finding was that polygenic statin LDL-C lowering did not contribute to the statin-induced NOD effect. This suggests that the mechanisms underlying statin-induced NOD may be peripheral to statin’s general cholesterol-lowering efficacy. Interestingly, we found one candidate variant (rs17238484 in the *HMGCR* locus) whose interaction with statin use was associated with statin-induced NOD (1.04, 95% CI 0.95-1.15, *P*=.04). As a proxy for statin HMG-CoA reductase inhibition, rs17238484 has previously been associated with NOD with a similar effect size as our study (odds ratio 1.02, 95% CI 1.00-1.05) [5]. Thus, we view our finding, specifically with rs17238484, as hypothesis-testing rather than exploratory. Swerdlow et al. identified this association in the placebo-treated arm of a statin study. Thus our study, extends the preexisting knowledge on this association by showcasing it as a true pharmacogenetic effect. Swerdlow et al. also found a small effect on NOD risk of another statin proxy allele on *HMGCR*, rs12916 (odds ratio 1.06, 95% CI 1.03-1.09); we did not find an interaction with this variant, although our point estimate followed the same direction of effect (HR 1.04, 95% CI 0.95-1.13) [5]. Swerdlow et al. had a much larger study population (N=223,463 versus N=16,479) and was not investigating an interaction effect (due to the lack of a statin user arm). Given the relatively lower power of our study, lack of significant findings for our other candidate variants does not mean that those pathways are irrelevant for statin NOD. Future studies in larger study populations could help elucidate the role of these other modifiers for statin-induced NOD. Nevertheless, the small effect that we and Swerdlow et al. observed with rs17238484 suggests that any potential role for statin HMG-CoA reductase inhibition in statin-induced NOD is only a small contribution.

These observations altogether are consistent with statin pleiotropy having a strong role in statin-induced NOD development. There are numerous statin effects independent of LDL-C lowering thought to mediate therapeutic benefit or harm [51]. Park et al., for example, found three independent genome-wide significant loci linking statin use to NOD [41]. All loci were associated with diabetes processes, with two specifically linked to insulin secretion. Barrow et al. strengthens the link to insulin secretion and statin pleiotropy, discussing that in some studies of statin-induced NOD cell models, decreased glucose-stimulated insulin secretion was rescued by non-cholesterol products of the mevalonate pathway. In contrast, cholesterol products of the mevalonate pathway did not rescue decreased glucose-stimulated insulin secretion [52]. These study results in tandem with ours should direct scientists towards broad effects for future investigations identifying the molecular mechanisms underlying statin-induced NOD. Robust analytical instruments that can capture these other effects are critical for the future studies. Our study has clinical implications for patients receiving statin therapy. Statin-induced NOD is a well-established adverse drug reaction [1]. Clinical guidelines recommend for health care providers to assess statin-induced NOD risk in patients before statin initiation. However, the benefits of statin on preventing ASCVD are shown to outweigh statin-induced NOD risks [53]. Thus, even when risk factors for statin-induced NOD are identified or NOD develops in statin users, it is recommended to proceed with therapy whenever indicated in everyone. However, emerging evidence is suggesting that the benefit to risk ratio of statins regarding MI and statin-induced NOD are not uniform on a population-wide scale [4]. There may be patient subgroups for whom statin-induced NOD risk is so high relative to MI prevention benefits that it would be more favorable to discontinue (e.g., switching to an alternative lipid-lowering treatment) or modify statin therapy. Therefore, a new paradigm to statin-induced NOD prevention that deviates from the current one-size-fits-all approach may prove fruitful. The precision medicine approach employed by our current study gets us closer to this paradigm. Our results ultimately demonstrate a minimal contribution of statin LDL-C lowering on statin-induced NOD. Additional studies, including the elucidation of putative off-target effects, would more fully characterize underlying statin-induced NOD mechanisms and corresponding clinical implications as well as determine if a precision medicine approach has utility in routine care.

In summary, we determined that statin-induced NOD may be at most minimally attributable to statin LDL-C lowering. Future studies that identify additional factors underlying statin-induced NOD would inform strategies for avoiding this devastating adverse drug reaction while maximizing statin benefit to ultimately improve outcomes on a population-wide scale.

## Data Availability

The dataset supporting the conclusions of this article is available in the All of Us Research Program repository, https://allofus.nih.gov/.

## List of abbreviations

ACAF: Allele Count/Allele Frequency
AoURP: All of Us Research Program
ASCVD: Atherosclerotic cardiovascular disease
BMI: Body mass index
CI: Confidence interval
CVD: Cardiovascular disease
EHR: Electronic health records
HDL-C: High-density lipoprotein cholesterol
HR: Hazard ratio
ICD: International Classification of Diseases
LDL-C: Low-density lipoprotein cholesterol
LDLR: Low-density lipoprotein receptor
MR: Mendelian randomization
NIH: National Institutes of Health
NOD: New-onset diabetes
PGS: Polygenic score
RCT: Randomized controlled trials
srWGS: Short read whole genome sequencing
TG: Triglycerides

## Acknowledgements

We gratefully acknowledge the National Institutes of Health’s *All of Us* program including its participants for their contributions, without whom this research would not have been possible.

