## Supplemental Figures and Tables for "Evaluating the causal role of statin LDL-C lowering in statin-induced new-onset diabetes: a Mendelian randomization study"

### Supplement

#### Supplemental Methods

<u>All of Us Research Program (AoURP) resources used.</u> Pharmacy dispensing records include statins (lovastatin, rosuvastatin, simvastatin, atorvastatin, pravastatin, fluvastatin, and pitavastatin), drugs associated with type 1 diabetes mellitus (insulin aspart protamine, human; insulin aspart, human; insulin degludec; insulin detemir; insulin glargine; Insulin glulisine, human; insulin isophane; Insulin lispro; insulin lispro protamine, human; insulin, regular, beef; insulin, regular, human; insulin, regular, pork; pramlintide), and drugs associated with type 2 diabetes (acarbose, albiglutide, alogliptin, canagliflozin, chlorpropamide, colesevelam, dapagliflozin, dulaglutide, empagliflozin, exenatide, glimepiride, glipizide, glyburide, linagliptin, liraglutide, lixisenatide, metformin, miglitol, nateglinide, pioglitazone, repaglinide, rosiglitazone, saxagliptin, semaglutide, sitagliptin, tolazamide, troglitazone). International Classification of Diseases (ICD) codes included those for type 1 diabetes mellitus (ICD-9: 250.x1, 250.x3; ICD-10: ICD10CM: E10.36, E10.620, E10.21, E10.40, E10.51, E10.621, E10.65, E10.641, E10.649, E10.11, E10.10, E10.63, E10.618, E10.29, E10.39, E10.628, E10.622, E10.69, E10.8, E10.311, E10.319, E10.9), type 2 diabetes mellitus (ICD-9: 250.x0, 250.x2; ICD-10: E11.36, E11.620, E11.21, E11.40, E11.51, E11.621, E11.65, E11.01, E11.00, E11.641, E11.649, E11.618, E11.29, E11.39, E11.638, E11.628, E11.622, E11.69, E11.630, E11.8, E11.311, E11.319, E11.9), gestational diabetes (ICD-9: 648.8, 648.0; ICD-10: O24.4), and hypertension (ICD-9: 401.x, ICD-10: I10.x). Laboratory measurements included fasting glucose (serum, plasma), random glucose (blood, serum, plasma), hemoglobin A1c (blood), triglycerides (blood, serum, plasma), low-density lipoprotein cholesterol (serum, plasma), and high-density lipoprotein cholesterol (serum, plasma) [1].

### Supplemental Results

**Supplemental Figure 1.** Risk of NOD stratified by clinical characteristics

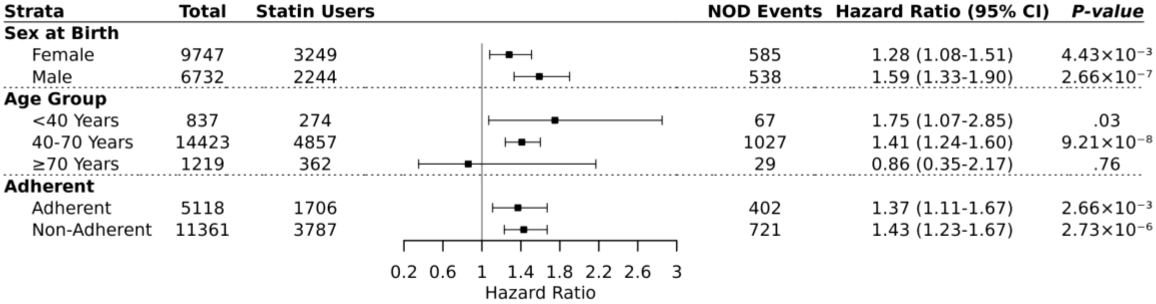


| **Strata** | **Total** | **Statin Users** | **NOD Events** | **Hazard Ratio (95% CI)** | ***P-value*** |
| --- | --- | --- | --- | --- | --- |
| **Sex at Birth** | | | | | |
| Female | 9747 | 3249 | 585 | 1.28 (1.08-1.51) | $4.43 \times 10^{-3}$ |
| Male | 6732 | 2244 | 538 | 1.59 (1.33-1.90) | $2.66 \times 10^{-7}$ |
| **Age Group** | | | | | |
| <40 Years | 837 | 274 | 67 | 1.75 (1.07-2.85) | .03 |
| 40-70 Years | 14423 | 4857 | 1027 | 1.41 (1.24-1.60) | $9.21 \times 10^{-8}$ |
| ≥70 Years | 1219 | 362 | 29 | 0.86 (0.35-2.17) | .76 |
| **Adherent** | | | | | |
| Adherent | 5118 | 1706 | 402 | 1.37 (1.11-1.67) | $2.66 \times 10^{-3}$ |
| Non-Adherent | 11361 | 3787 | 721 | 1.43 (1.23-1.67) | $2.73 \times 10^{-6}$ |

Forest plot depicting NOD risk stratified by sex at birth, age group, and adherence status. Groups consist of eligible statin users and their propensity-matched nonusers (1:2). No groups had statistically significant heterogeneity. Age groups chosen based on AHA statin benefit guidelines [2]. Adherence determined based on proportion of days covered by statin prescriptions during follow-up period. Statin users with at least 80% days covered were considered adherent.

CI, confidence interval; NOD, new-onset diabetes

**Supplemental Figure 2.** Risk of NOD stratified by statin regimen characteristics

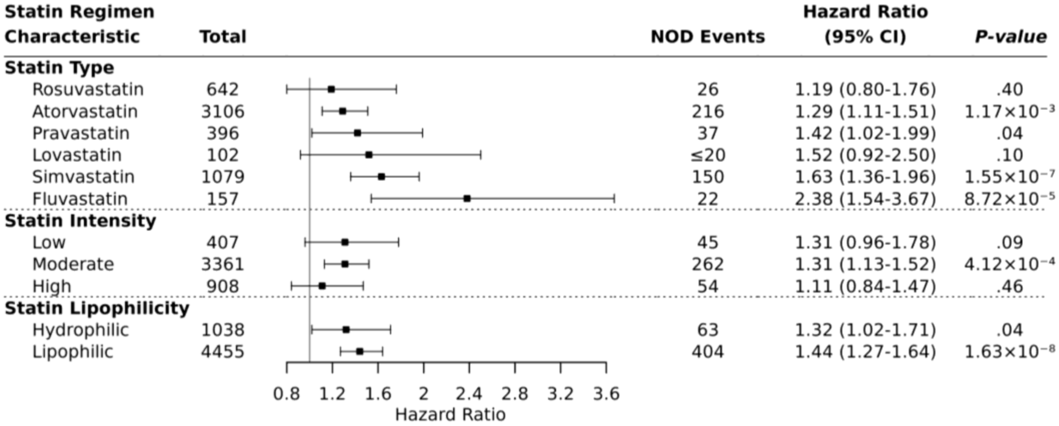


| **Statin Regimen Characteristic** | **Total** | **NOD Events** | **Hazard Ratio (95% CI)** | ***P-value*** |
| --- | --- | --- | --- | --- |
| **Statin Type** | | | | |
| Rosuvastatin | 642 | 26 | 1.19 (0.80-1.76) | .40 |
| Atorvastatin | 3106 | 216 | 1.29 (1.11-1.51) | $1.17 \times 10^{-3}$ |
| Pravastatin | 396 | 37 | 1.42 (1.02-1.99) | .04 |
| Lovastatin | 102 | ≤20 | 1.52 (0.92-2.50) | .10 |
| Simvastatin | 1079 | 150 | 1.63 (1.36-1.96) | $1.55 \times 10^{-7}$ |
| Fluvastatin | 157 | 22 | 2.38 (1.54-3.67) | $8.72 \times 10^{-5}$ |
| **Statin Intensity** | | | | |
| Low | 407 | 45 | 1.31 (0.96-1.78) | .09 |
| Moderate | 3361 | 262 | 1.31 (1.13-1.52) | $4.12 \times 10^{-4}$ |
| High | 908 | 54 | 1.11 (0.84-1.47) | .46 |
| **Statin Lipophilicity** | | | | |
| Hydrophilic | 1038 | 63 | 1.32 (1.02-1.71) | .04 |
| Lipophilic | 4455 | 404 | 1.44 (1.27-1.64) | $1.63 \times 10^{-8}$ |

Forest plot depicting NOD risk based on characteristics of statin regiment at index. Index defined as the first statin prescription for eligible statin users. Pitavastatin was excluded due to having fewer than 20 users. Fluvastatin had statistically significant heterogeneity from rosuvastatin ($P=0.00205$), atorvastatin ($P=0.00101$), pravastatin ($P=0.0147$), and simvastatin ($P=0.0234$). Statin intensity determined based on type and dose using ACC/AHA classifications [3]. 817

statin users were missing dosage data and were excluded from the intensity analysis along with. Lipophilicity determined based on statin type.

CI, confidence interval; NOD, new-onset diabetes

**Supplemental Table 1**. Estimated smallest detectable new-onset diabetes hazard ratios per risk allele in candidate genetic instruments at 80% power and a Type I error probability of 5%.

| Instrument (locus) | Statin users | Nonusers |
| --- | --- | --- |
| rs4149056 (*SLC01B1*) | 1.29-1.49 | 1.23-1.41 |
| rs429358 (*APOE*) | 1.30-1.49 | 1.29-1.48 |
| rs7412 (*APOE*) | 1.45-1.67 | 1.31-1.5 |
| rs17238484 (*HMGCR*) | 1.25-1.44 | 1.20-1.38 |
| rs12916 (*HMGCR*) | 1.20-1.39 | 1.17-1.35 |
| rs10455872 (*LPA*) | 1.40-1.61 | 1.40-1.61 |

**Supplemental Table 2**. Univariate $R^2$ and F-statistics for genetic instruments used to proxy statin-induced LDL-C lowering efficacy in All of Us eligible statin user cohort.

| Instrument (locus) | $R^2$ | F-statistics |
| --- | --- | --- |
| rs4149056 (*SLC01B1*) | 0.000317 | 1.74 |
| rs429358 (*APOE*) | 0.00184 | 10.13 |
| rs7412 (*APOE*) | 0.000691 | 3.79 |
| rs17238484 (*HMGCR*) | 0.000215 | 1.18 |
| rs12916 (*HMGCR*) | 0.000229 | 1.26 |
| rs10455872 (*LPA*) | 0.00238 | 13.12 |
| Polygenic score | 0.00208 | 11.47 |

**Supplemental Table 2.** Variants included in on-target statin efficacy polygenic score.

| Genes[a] | SNP | Effect Allele | Weight[b] | Standard Error | P value | Chr | Position[c] | Effect Allele Frequency[d] |
| --- | --- | --- | --- | --- | --- | --- | --- | --- |
| *ARID1A* | rs77216962 | T | -0.1871 | 0.0409 | 4.87E-06 | 1 | 26744377 | 0.0155 |
| None found | rs10924986 | T | -0.0927 | 0.0199 | 3.13E-06 | 1 | 236293993 | 0.0455 |
| *ACMSD* | Not available | TTTTG | -0.0701 | 0.0146 | 1.58E-06 | 2 | 134838382 | 0.1122 |
| *IGF2R* | rs1116262 | G | -0.1568 | 0.034 | 4.13E-06 | 6 | 160049848 | 0.0157 |
| *IGF2R* | rs6925867 | A | -0.1605 | 0.0342 | 2.67E-06 | 6 | 160062133 | 0.0154 |
| *IGF2R* | rs2297360 | C | -0.161 | 0.0343 | 2.61E-06 | 6 | 160072085 | 0.0153 |
| *IGF2R* | rs2297361 | T | -0.1634 | 0.034 | 1.59E-06 | 6 | 160075785 | 0.0155 |
| *CHP1P2, IGF2R* | rs9457834 | T | -0.1655 | 0.0341 | 1.23E-06 | 6 | 160092611 | 0.0155 |
| *IGF2R* | rs9456502 | C | -0.1659 | 0.0345 | 1.50E-06 | 6 | 160099736 | 0.0154 |
| *IGF2R* | rs10080371 | G | -0.1684 | 0.035 | 1.51E-06 | 6 | 160111043 | 0.0146 |
| None found | rs111226116 | C | -0.1544 | 0.0334 | 3.87E-06 | 6 | 160113908 | 0.0161 |
| None found | rs9457840 | T | -0.1689 | 0.0334 | 4.19E-07 | 6 | 160120316 | 0.0164 |
| *SLC22A1* | rs3798175 | G | -0.1614 | 0.0348 | 3.57E-06 | 6 | 160131545 | 0.0149 |
| *SLC22A2* | rs186872177 | G | -0.2388 | 0.0508 | 2.59E-06 | 6 | 160234299 | 0.0123 |
| *SLC22A2* | rs10080815 | T | -0.2298 | 0.0318 | 5.02E-13 | 6 | 160266380 | 0.0214 |
| None found | rs9295127 | C | -0.2357 | 0.0315 | 7.43E-14 | 6 | 160330091 | 0.0203 |
| None found | rs9457906 | C | -0.2259 | 0.0306 | 1.57E-13 | 6 | 160338521 | 0.0204 |
| *SLC22A3* | rs1510226 | T | -0.2242 | 0.0302 | 1.16E-13 | 6 | 160395377 | 0.0207 |
| *SLC22A3* | rs117446263 | G | -0.1608 | 0.0335 | 1.54E-06 | 6 | 160426539 | 0.0235 |
| *SLC22A3* | rs9457925 | G | -0.2365 | 0.0311 | 2.77E-14 | 6 | 160427711 | 0.019 |
| *LPAL2* | rs1510224 | T | -0.238 | 0.0313 | 2.97E-14 | 6 | 160473846 | 0.0185 |
| *LPAL2* | rs9457927 | A | -0.2562 | 0.0325 | 3.44E-15 | 6 | 160489250 | 0.0176 |
| *LPAL2* | rs117733303 | A | -0.2264 | 0.0305 | 1.10E-13 | 6 | 160501838 | 0.0199 |
| *LPAL2* | rs151181359 | A | -0.223 | 0.0332 | 2.03E-11 | 6 | 160513493 | 0.0166 |
| None found | rs7452960 | G | -0.2296 | 0.0313 | 2.28E-13 | 6 | 160520609 | 0.0188 |
| *LPA* | rs3798220 | T | -0.2424 | 0.0315 | 1.47E-14 | 6 | 160540105 | 0.0188 |
| *LPA* | rs12210186 | A | -0.0702 | 0.0133 | 1.33E-07 | 6 | 160557965 | 0.1333 |

| | | | | | | | | |
|---|---|---|---|---|---|---|---|---|
| *LPA* | rs74617384 | A | -0.1677 | 0.0164 | 1.62E-24 | 6 | 160576086 | 0.071 |
| *LPA* | rs55730499 | C | -0.1699 | 0.0162 | 1.21E-25 | 6 | 160584578 | 0.0726 |
| *LPA* | rs140570886 | T | -0.2298 | 0.032 | 7.26E-13 | 6 | 160591981 | 0.0203 |
| *LPA* | Not available | AC | -0.1557 | 0.0266 | 4.81E-09 | 6 | 160654352 | 0.0309 |
| *RP1-81D8.4* | rs56393506 | C | -0.0879 | 0.011 | 1.66E-15 | 6 | 160668275 | 0.1735 |
| None found | rs2315065 | C | -0.1251 | 0.0147 | 2.16E-17 | 6 | 160687112 | 0.0902 |
| None found | rs186696265 | C | -0.2828 | 0.0364 | 7.61E-15 | 6 | 160690668 | 0.0137 |
| *PLG* | rs4252185 | T | -0.1295 | 0.016 | 4.95E-16 | 6 | 160702419 | 0.0838 |
| *RP3-428L16.1* | rs143843429 | A | -0.1966 | 0.0329 | 2.26E-09 | 6 | 160962047 | 0.019 |
| *MAP3K4* | rs141766382 | G | -0.1804 | 0.0328 | 4.02E-08 | 6 | 161022907 | 0.0187 |
| *SLCO1B1* | rs12317268 | A | -0.0696 | 0.0115 | 1.33E-09 | 12 | 21199607 | 0.1572 |
| *SLCO1B1* | rs11045879 | T | -0.066 | 0.0112 | 4.17E-09 | 12 | 21229685 | 0.1668 |
| *TRAV33* | rs80219309 | A | -0.1529 | 0.0324 | 2.42E-06 | 14 | 22190634 | 0.0168 |
| *TRD-AS1* | rs7150514 | G | -0.151 | 0.0318 | 2.08E-06 | 14 | 22208287 | 0.0173 |
| *TRD-AS1* | rs75992735 | G | -0.1527 | 0.0324 | 2.47E-06 | 14 | 22223791 | 0.0168 |
| *TRD-AS1* | rs117074804 | C | -0.1625 | 0.0342 | 2.01E-06 | 14 | 22232477 | 0.0154 |
| *TRD-AS1* | rs150832160 | T | -0.1651 | 0.0328 | 4.85E-07 | 14 | 22259479 | 0.0174 |
| None found | rs117796104 | T | -0.1309 | 0.0276 | 2.11E-06 | 15 | 94183820 | 0.0388 |
| None found | rs4806921 | G | 0.0807 | 0.0165 | 1.02E-06 | 19 | 3346720 | 0.1912 |
| *ZNF285* | rs62116778 | G | 0.1262 | 0.027 | 2.95E-06 | 19 | 44389907 | 0.0336 |
| *ZNF180* | rs143777867 | G | 0.2297 | 0.0417 | 3.53E-08 | 19 | 44474408 | 0.0112 |
| None found | rs74747585 | T | 0.14 | 0.0306 | 4.74E-06 | 19 | 44535983 | 0.0207 |
| *CEACAM16-AS1* | rs151330717 | G | 0.1734 | 0.036 | 1.51E-06 | 19 | 44693694 | 0.0173 |
| ENSG00000288773 | rs1531517 | G | 0.085 | 0.0174 | 1.09E-06 | 19 | 44738916 | 0.0747 |
| *BCL3* | rs62117205 | T | 0.1263 | 0.0196 | 1.29E-10 | 19 | 44752009 | 0.0607 |
| *CBLC* | rs148933445 | G | 0.2195 | 0.0361 | 1.27E-09 | 19 | 44799247 | 0.0169 |
| *BCAM* | rs28399657 | A | 0.1138 | 0.0247 | 4.03E-06 | 19 | 44815094 | 0.0314 |
| *BCAM* | rs118147862 | G | 0.2085 | 0.0255 | 3.07E-16 | 19 | 44816374 | 0.0333 |
| *NECTIN2* | rs112422902 | G | 0.1611 | 0.0261 | 7.08E-10 | 19 | 44865946 | 0.0336 |
| *NECTIN2* | rs73052307 | T | 0.0736 | 0.0133 | 3.41E-08 | 19 | 44881148 | 0.1399 |
| *TOMM40* | rs34404554 | C | -0.0696 | 0.0118 | 4.19E-09 | 19 | 44892652 | 0.1453 |

| | | | | | | | | |
|---|---|---|---|---|---|---|---|---|
| *TOMM40* | rs11668327 | G | 0.0727 | 0.0124 | 5.18E-09 | 19 | 44895376 | 0.1665 |
| *TOMM40* | rs61679753 | T | 0.196 | 0.0251 | 5.66E-15 | 19 | 44897490 | 0.0342 |
| *TOMM40* | rs111784051 | T | 0.2147 | 0.0279 | 1.58E-14 | 19 | 44899005 | 0.0296 |
| *APOE* | rs769446 | T | 0.0977 | 0.0197 | 7.45E-07 | 19 | 44905371 | 0.0701 |
| ENSG00000280087 | rs7256200 | G | -0.0979 | 0.0131 | 9.04E-14 | 19 | 44912678 | 0.1344 |
| None found | rs814573 | A | -0.0669 | 0.0139 | 1.55E-06 | 19 | 44921094 | 0.1611 |
| *APOC4* | rs12721109 | G | 0.1848 | 0.0378 | 1.04E-06 | 19 | 44943964 | 0.0163 |
| *CLPTM1* | rs146390218 | A | 0.1524 | 0.0334 | 5.00E-06 | 19 | 44975095 | 0.0241 |
| *CLPTM1* | rs117261169 | C | 0.2115 | 0.0394 | 7.89E-08 | 19 | 44987774 | 0.0159 |
| LOC100128398 | rs118011459 | A | 0.2081 | 0.0444 | 2.77E-06 | 19 | 58007463 | 0.014 |

[a]Genes within 1kb of variants.

[b]Represents the predicted statin-induced log-normalized percent change in LDL-C in participants with European ancestry from original genome-wide association study [4].

[c]Using the GRCh38/hg38 version of the human genome assembly

[d]In the original genome-wise association study population (European ancestry, n = 28,616) [4].

Chr, chromosome; LDL-C, low-density lipoprotein cholesterol; PS, polygenic score, SNP, single nucleotide polymorphism
